# Process and flow of molecular profiling in metastatic Colorectal cancer in a community hospital

**DOI:** 10.64898/2026.12.04.26369618

**Authors:** Dorothy Sue Lo, Catherine Streutker, Linda Karnay, Suneil Khanna

## Abstract

Last year, more than 25,000 Canadians were diagnosed with colorectal cancer (CRC). As more treatment options become available for many of these patients, the treatment algorithm has become more complex. Molecular profiling results are essential to inform optimal treatment decisions. However, there is concern regarding delays in obtaining molecular testing results and with differences in reporting details could limit their clinical utility. There is a paucity of published research addressing the processes involved in molecular testing in metastatic CRC (mCRC) in a community hospital setting. This retrospective chart audit study provides quantitative and qualitative information regarding molecular testing relating to mCRC, highlights some promising efficiencies, and helps to inform potential pilot projects to address some of these challenges.

**Simple Summary:** Colon cancer is common. There are increasing number of treatment options in the metastatic setting. Information about specific cancer mutations helps to guide decisions regarding treatment. However, cancer mutation testing can be challenging. This study showed how common different mutations can be in the setting of metastatic colon cancer. It also showed how complex cancer mutation testing can be and identified where improvements can be made in testing for these mutations.

## Introduction

Colon cancer is common, with more than 25000 Canadians diagnosed with this disease in 2025, and approximately a quarter have metastatic disease at the time of initial diagnosis. The systemic therapy treatment algorithm in CRC has changed significantly over the years. Previously, it was relatively simple in that first-line options were combination chemotherapy of FOLFOX or FOLFIRI with an anti-VEGF monoclonal antibody bevacizumab. With the development of targeted treatment options for many of these patients, the treatment landscape has become more complex. The ongoing transition from a generalized organ approach to therapy to one that is personalized and incorporates information about molecular profiles about the malignant condition requires increased pathology testing, more processes and more coordination between departments. With this better understanding of the different molecular characteristics of mCRC, we can tailor our treatment approaches. We consider immunotherapy for those patients with deficient mismatch repair (dMMR) disease, and anti-EGFR monoclonal antibody with chemotherapy backbone for those with left sided RAS wild type disease. There is also the option of encorafenib and cetuximab for patients who harbour BRAF V600 mutation as per the BREAKWATER [1] and BEACON [2] clinical trials. Numerous trials are ongoing for other potential targets in mCRC. A recent publication identified disparities in molecular testing in metastatic CRC both in terms of quality and timing. [3]

The discussion at a Canadian conference in which the main objective was to identify challenges and opportunities for change in terms of equitable and timely access to biomarker testing and reporting at the education, delivery, laboratory, patient, and health-system levels in Canada was summarized in a publication. [4] The identified challenges included: limited patient and clinician awareness of genomic medicine options, failure by clinicians to discuss genomic medicine with patients, delays in or no access to hereditary testing, lack of timely reporting of results, intra- and inter-provincial disparities in access, lack of funding for patients to access testing and for laboratories to provide testing, lack of standardized testing, and impact of social determinants of health. Given that many community hospitals need to rely on and coordinate with academic institutions to perform molecular testing, there are likely additional complexities for mCRC diagnostic work-up at a community hospital.

Therefore, this study aimed to provide information on the outcomes, processes and challenges involved in molecular testing in a community setting. The ultimate goal is to better inform potential solutions.

## 2. Materials and Methods

Institutional research board approval was granted February 2026. The in-house EPIC analysts team assisted in identifying patients with a diagnosis of mCRC that were considered for systemic therapy or who received systemic therapy within the last two years.

The two data abstractors worked and recorded information independently and then worked together to review and resolve any discrepancies. The patient charts were reviewed to collect information on tissue specimens in terms of diagnosis, mutations, timelines, dates, and process of molecular testing.

There was a qualitative component. Written informed consent was obtained from all subjects involved in the study. Medical oncologists, pathologists, pathology and oncology clinic clerical staff, and drug access navigator were interviewed face to face. Qualitative data was obtained by asking staff to clarify their workflow. Pathology and oncology clerical and medical staff were asked if they perceived any gaps in molecular testing in mCRC and if so, if they had recommendations

## 3. Results

### 3.1. Biomarker testing samples

There were 37 cases that were identified; 28 with colon cancer, 7 with rectal cancer, 1 small bowel and one synchronous colon and rectal cancer.(Table 1) Eighty-nine percent of cases had mismatch repair (MMR) results available in the electronic medical records (EMR). Eighty-one percent of the cases had next generation sequencing (NGS) results available in the electronic medical records (EMR). In almost all cases where testing performed, it was performed once. The majority of molecular/ NGS testing was performed at one of 2 labs: 56% of cases were tested at St. Michael’s (SMH) and 33% at Sunnybrook (SB), unclear in 6.7%, 3.3% at Mount Sinai (MSH). Just over half of the NGS tests (56.7%) of NGS testing were on biopsy specimens. Testing on surgical specimens could have been from resection of the tumor primary or from a metastatectomy specimen. In 80% of cases, NGS and MMR were performed on the same specimen.

**Table 1:** Specific biomarkers identified and their frequencies in this cohort.

| Biomarker |  |  | Number of cases | Proportion of all available biomarker reports |  |
|---|---|---|---|---|---|
| dMMR |  |  | 4 | 13.3% | denominator is 33 available MMR reports |
| BRAF-V600E |  |  | 5 | 16.7% |  |
| BRAF-G469A |  |  | 1 | 3.3% | denominator is 30 available NGS reports |
| PIK3CA |  |  | 6 | 20.0% |  |
| EGFR point mutation |  |  | 1 | 3.3% |  |
| Her2 | point mutation |  | 3 | 10.0% |  |
| PTEN |  |  | 1 | 3.3% |  |
| Kras G13D |  |  | 3 | 10.0% |  |
| KRAS G13A |  |  | 4 | 13.3% |  |
| KRAS G12V |  |  | 3 | 10.0% |  |
| Kras G12A |  |  | 1 | 3.3% |  |
| Kras L19F |  |  | 1 | 3.3% |  |
| NRAsQ61R |  |  | 1 | 3.3% |  |
| FBXW7 |  |  | 2 | 6.7% |  |
| PTEN |  |  | 1 | 3.3% |  |
| nRAS pG12S |  |  | 1 | 3.3% |  |
| RAS-A146V |  |  | 1 | 3.3% |  |

In terms of MMR results, 12.2% of cases had deficient MMR status; correspondingly 87.8% had proficient MMR status. The NGS results informed that 20% of cases had PIK3CA mutation, 16.7% of cases had BRAF v600E mutation, 50% of cases had KRAS or NRAS mutations, 3.3% had PTEN mutation, 3.3% had EGFR point mutation, 3.3% had a non V600E BRAF mutation, and 6.7% had a FBXW7 mutation.

### 3.2. Biomarker testing timelines

From the clinical notes, in 38% of cases, medical oncologists noted needing or wanting to expedite results, awaiting results or planning to contact the pathology department regarding NGS results. In 32% of cases, medical oncology notes specifically documented requesting NGS.

There was a wide timeline range for receiving MMR results; measured as time from date of specimen collection to date of results being available on EMR. The range was 2 to 752 calendar days, and the 3 lengthiest times were 752, 375 and 110 calendar days. If these outliers were removed, then all cases were within 90 days and averaged 19.9 days (weekends included). There was also a wide timeline range for receiving NGS results, with 26% of cases taking more than 90 days from specimen collection to results reporting. If excluding these 26% of cases, with the rationale that the time lag is relating to delay in request rather than a specific step once testing request initiated, then the average would be 35.9 days (weekends included).

In 79.3% of cases, first line systemic therapy (1L) had not started at the time of NGS request. In 53.3% of cases, 1L treatment had not started at time of NGS results reporting, 3.3% was on same date as starting 1L treatment, and results were requested and reported in third-line in 3.3%. In some cases, there were delays in specific steps in the process such as uploading the NGS results onto EMR once they were available from another lab testing facility.

### 3.3. Qualitative results from staff interviews

Structured interviews with 12 staff members, including five medical oncologists, a pathologist, three oncology clerical staff members, one lab technician, one drug access navigator, and 1 pathology admin staff, indicated that a standardized streamlined path for requesting and receiving molecular test results did not exist. They also noted the difficulty in tracking the process. Multiple interviewees expressed that a standardized streamlined path would be helpful in terms of workflow and timelines.

Interviewees cited multiple challenges including increasing case volumes requiring molecular testing, human resource shortages, limited coverage during staff absences and increase complexities and increased number of steps in the process when multiple different labs at different hospitals can be involved even in the initial preparation of specimen slides. It was noted that automation and better use of EMR and reducing the reliance on specific human steps would also improve workflow and timelines

## 4. Discussion

Molecular profiling has and continues to change cancer care, impact prognostication and also optimization of systemic therapy decisions. This study noted that even in a small sample size of patients with mCRC, there were 17 different specific mutations identified. Many of these mutations could inform systemic therapy decisions ie. dMMR, BRAF v600E and the NRAS and KRAS mutations. In the future, other biomarkers/mutations are likely to inform systemic therapy decisions in the future as there are rapid developments in targeted drug development.

For molecular test results to maximize their clinical utility, the results need to be timely and reported effectively. While we are aware that molecular testing involves numerous steps, we are not completely attuned to the complexities of the workflow in pathology and molecular testing laboratories. This study highlighted the complexities of molecular testing in multiple ways. It was noted that there were 4 hospital labs (own local community hospital and 3 outside other hospital labs) that contributed to molecular testing even with this small sample size. The different labs that performed the molecular tests influenced how the results were reported on the local hospital EMR. This study further demonstrated the variability within the process in that the timelines from specimen collection to results availability on the local EMR also ranged significantly. The qualitative information illustrated the multiple and varied paths to request and track molecular test results.

The variability in reporting of molecular results highlights the difficulties in getting reports in a timely way for treatment decisions to be made. For cases with significantly increased turn-around time, while the specific reason for lengthier time lines was not apparent in all cases, in some cases it could be partially explained by remote initial diagnosis of metastatic disease dating back more than a decade, or atypical presentations of metastatic disease eg. a solitary metastatic site or Kruckenberg’s tumor.

In addition, in Ontario NGS testing is only approved for clinical stage III tumours. [5] While pathologists should be reflexively ordering mis-match repair proteins for all colorectal carcinomas, molecular testing is not routinely ordered on earlier stage cancers or on biopsies with adenocarcinoma as the stage is not known – pathologists must wait for oncologist requests to let them know the need for NGS testing. This causes significant delays.

While it was not the goal of this study, challenges in reviewing and finding data were identified. There were multiple challenges with data abstraction, including availability of reports on the EMR, sorting and lack of sorting of information, incomplete views, mis-communication, different conventions were reporting dates of reports, lack of consistent formatting. While these challenges made data abstraction more effortful than expected, these challenges could pose a greater hurdle in a busy clinic setting when clinicians are attempting to find essential reports for their patients. Hopefully information regarding challenges of finding molecular profiling results even when they are available on the EMR, can help guide EMR interface improvements.

While the data regarding molecular profiling obtaining from this study is important to provide information about the processes, and the workflow challenges, it is more practical and useful to use these insights to identify opportunities to close gaps. Improvements made in the near future are critical as the reliance on molecular profiling is rapidly increasing in cancer care. Any improvements made in the workflow and quality of reporting in molecular profiling for mCRC will likely translate to improvements in other tumour types.

Stemming from these results, we propose four potential quality improvement pilot projects to improve access and timeliness of biomarker results:

1. Development of a navigator pathway by which biomarker results can be ordered at the time of triage and subsequently tracked so that they are available when needed at oncologist appointments. 2. Developing a “flag” in our electronic medical record that is viewable by clinicians outside the pathology lab. This flag will alert clinicians that molecular tests are pending or available. Using this system, we could also run reports to ensure that tests aren’t “lost” or delayed.3. Standardization of molecular reporting in a synoptic manner. 4. Reviewing laboratory workflow to ensure that results ordering and tracking continues to occur during staff absences.

## Conclusions

The development of molecular tests and the advances in drug development that target cancer driver mutations has been revolutionary. Cancer Care Ontario’s Comprehensive Cancer Biomarker Testing Program guidelines for mCRC specify reflex testing on newly diagnosed tumours with invasive colorectal carcinoma for MMR and NGS/molecular testing for BRAF, KRAS, NRAS and PIK3CA for advanced mCRC or small bowel carcinoma. [5]

To maximize the clinical impact of these molecular results, the process of testing needs to be timely, efficient and results need to be readily available. This study reinforces the importance of molecular testing in mCRC and noted the multitude of mutations identified. It highlighted the complexities and the multiple inefficiencies and challenges in the process, identifying opportunities for improvement. Given that the ultimate benefit of reviewing the local landscape of molecular profiling is to guide quality improvement, this project has led to the proposal of 4 potential pilot projects aiming to optimize the implementation of molecular profiling and allow for further integration of increasing targeted treatment options in systemic therapy decision-making.

## Author Contributions

Conceptualization D.L.; methodology, DL, LK.; validation DL, LK. formal analysis, D.L., C.S; investigation, D.L., L.K.; resources, D.L, L.K; data curation, D.L.; writing—original draft preparation, D.L.; writing—review and editing, D.L. C.S, S.K.; project administration, L.K.; funding acquisition, D.L. All authors have read and agreed to the published version of the manuscript.

## Data Availability

All data produced in the present work are contained in the manuscript

## Institutional Review Board Statement

“The above noted study has been reviewed through a delegated process (not by Full Board review). The views of the Unity Health Toronto Research Ethics Board (REB) have been documented and resolved. The REB approves the study as it is found to comply with relevant research ethics guidelines, as well as the Ontario Personal Health Information Protection Act (PHIPA), 2004. The REB hereby issues approval for the above named study for a period of 12 months from February 4, 2026. Continuation beyond that date will require further review of REB approval. REB number 25-263.

## Informed Consent Statement

Informed consent was obtained from all subjects involved in the study.

## Data Availability Statement

Unity Health Toronto does not maintain a general, open-access public data repository for raw study data due to strict patient privacy laws like PHIPA. Instead, original research data tied to specific publications are typically requested directly from the corresponding study authors. The data must be requested through a formal institutional pathway. The researcher serves as the internal sponsor to initiate the institutional data release process.

## Acknowledgments

In-house EPIC analysts for identifying patient cases that corresponded to the study cohort of interest

